# Hypertensive Disorders of Pregnancy in a Community-Based Cohort of Black Mothers: Incidence, Onset Timing, and Blood Pressure Trajectories

**DOI:** 10.64898/2026.12.07.26369871

**Authors:** Curisa M. Tucker, Abby J. Britt, Renee Byfield, Molly Szczech, Erica N. Davis, Alexis D. Amore, Nicole S. Carlson

## Abstract

**Objectives:** Hypertensive disorders of pregnancy (HDP) are a leading cause of maternal morbidity and are inequitably distributed, with Black mothers at elevated risk. Freestanding birth centers rely on prenatal risk selection, yet how often and when HDP appears in this setting is not well characterized. We described the prevalence, onset timing, and outcomes of HDP in an all-Black birth center cohort.

**Study design:** Descriptive analysis of a prospective cohort of 157 Black mothers initiating care at a freestanding birth center. HDP was diagnosed clinically using ACOG criteria, and onset timing (prenatal, intrapartum, or postpartum) was determined by systematic medical-record review.

**Main outcome measures:** HDP prevalence and onset timing; blood pressure across two prenatal and two postpartum visits; and maternal and neonatal outcomes by HDP status.

**Results:** Twenty-eight participants (17.8%) developed HDP. Onset was prenatal in 9 (5.7%), intrapartum in 11 (7.0%), and postpartum in 8 (5.1%); two-thirds of cases first appeared at or after the onset of labor. Participants with HDP were more likely to have a cesarean birth (39.3% vs 10.1%) and hospital transfer (55.0% vs 18.0%), and their blood pressure peaked at 1 to 2 weeks postpartum, higher than at any prenatal point. Neonatal outcomes did not differ by HDP status.

**Conclusions:** In a low-risk, all-Black birth center cohort, most hypertensive disease became apparent during labor or after birth rather than during pregnancy. These findings point to the value of blood pressure assessment in labor and structured early postpartum follow-up.

## Introduction

Hypertensive disorders of pregnancy (HDP), including gestational hypertension, preeclampsia, and eclampsia, are among the most common and consequential complications of pregnancy and remain a leading contributor to maternal morbidity and mortality in the United States.[1,2] The burden of HDP is disproportionately experienced by Black mothers, who have higher rates of both chronic hypertension and pregnancy-related hypertensive disorders than white mothers, as well as greater risk of associated severe maternal morbidity and mortality.[3,4,5] These disparities should not be interpreted as an inherent consequence of race; growing evidence implicates structural racism, inequitable access to high-quality care, and differential exposure to social and economic stressors as contributors to racial inequities in maternal cardiovascular health. [4,6,7]

Among Black mothers, HDP may also present with greater disease severity and earlier birth.[8] Beyond the immediate pregnancy, HDP is an important early-life marker of cardiovascular vulnerability, and Black mothers with a history of HDP have substantially elevated long-term risks of hypertension, stroke, and other cardiovascular outcomes.[9,10,11]

Community birth settings may offer advantages for mothers of color, although evidence to date is observational and limited. In the Strong Start initiative, birth center care was associated with reduced racial and ethnic disparities in perinatal outcomes compared with traditional models.[12] Most U.S. community birth centers offer midwifery-led care, a model shown to have advantages for lower-risk mothers,[13] including fewer interventions and fewer cesarean births,[14,15,16] with similar or improved neonatal outcomes.[12,17,18] Black mothers also report more respectful care in community than in hospital settings.[19] Many have called for greater access to midwifery-led birth center care for mothers of color, given its potential to advance birth equity through more attentive, personalized, and culturally competent care.[20]

While an extensive body of literature documents the burden of HDP in hospital-based populations, the timing of its onset in birth center settings remains poorly characterized. To our knowledge, no reports have examined HDP onset among individuals receiving midwife-led care in a birth center setting. This gap is important, because the development of HDP can necessitate transfer of care to higher-risk settings,[21] and delays in recognition could increase risk for maternal morbidity and mortality.[3,5,22] The purpose of this study is to examine the onset of HDP and subsequent blood pressure trajectories and outcomes in Black mothers in a midwife-led birth center setting.

## Methods

### Study design and setting

We conducted a descriptive analysis of a prospective cohort of expectant mothers receiving care at the Atlanta Birth Center, a freestanding, midwifery-led birth center in Atlanta, Georgia. Participants were enrolled after initiating prenatal care and followed through pregnancy and the early postpartum period to collect information on pregnancy course, body composition, social determinants of health, and physiologic changes. The parent cohort study was approved by the Emory University Institutional Review Board (#00002852), and all participants provided informed e-consent via REDCap.[23] The University of South Carolina Institutional Review Board determined this analysis to be exempt. The parent study was community-driven, guided by a community advisory board convened to ensure the research was conducted with and in service to the community of Black mothers associated with the center.[24] The self-named Community Accountability Partners, with varied experience in maternal-child health, provided input on study protocols, participant-facing materials, and interpretation and dissemination.[24]

### Sample

Inclusion criteria for the parent cohort study were a singleton pregnancy, self-identified Black race, pre-pregnancy BMI of 20–45.00 kg/m2, age 18–40 years, and English proficiency. Exclusion criteria were chronic medical conditions contraindicating midwifery-led care and fetal death prior to labor. For this analysis, we additionally excluded participants lost to postpartum follow-up for health-record abstraction. As a study of pregnancy, all participants were mothers assigned female at birth; sex was not analyzed as a study variable.

### Data sources and measures

Study data were collected and managed using REDCap electronic data capture tools hosted at Emory University.[25,26] For this analysis, data were abstracted from the health record and collected at two standardized prenatal study visits: an early visit (10–17 weeks’ gestation) and a late pregnancy visit (26–32 weeks). Gravidity and parity followed standard obstetric convention; participants with no prior term or preterm birth (≥24 weeks’ gestation) were classified as nulliparous. Mode of birth, hospital transfer, birth location, gestational age at birth, and birth weight were abstracted from the record. For small-for-gestational-age and congenital-anomaly indicators, records coded “unknown” were treated as absent, consistent with the cohort’s abstraction protocol. Race and ethnicity were self-reported using fixed categories.

### Hypertensive disorders of pregnancy and onset timing

HDP diagnoses were made by the birth center’s clinicians in accordance with American College of Obstetricians and Gynecologists (ACOG) criteria;[27] a blood pressure-based diagnosis required two readings ≥140/90 mmHg at least 6 hours apart, with laboratory and proteinuria criteria applied as indicated. Disease was classified as severe when the clinician documented preeclampsia with severe features. Onset timing was determined for every case by systematic health-record review conducted by the cohort’s principal investigator, a certified nurse-midwife, and each participant was classified into a single onset category (prenatal, intrapartum, or postpartum).

Postpartum onset was defined as a hypertensive disorder first diagnosed after birth in a participant without an antenatal diagnosis. When hypertension was present at more than one time point, the participant was assigned to the earliest onset. Any hypertensive disorder identified across the three windows counted toward overall HDP prevalence.

Blood pressure was recorded at the two prenatal study visits, abstracted from the record for the highest antenatal value, and measured at postpartum visits (1–2 and 4–6 weeks). Physiologically implausible values were set to missing prior to analysis.

### Statistical analysis

We summarized participant characteristics and outcomes using means (SD) for continuous variables and frequencies (percentages) for categorical variables, with denominators reflecting non-missing observations. Characteristics and outcomes were compared between participants with and without any HDP using the Welch t-test for continuous variables and the chi-square or Fisher exact test for categorical variables. Because the entire cohort self-identified as Black and received risk-selected birth-center care, observed rates were contextualized against published US population and birth-center estimates as descriptive comparisons rather than formal tests. Analyses were conducted in R version 4.6.0 (R Foundation for Statistical Computing, Vienna, Austria).

## Results

### Participants and analytic sample

Of 161 enrolled participants, two pregnancies ended in stillbirth and two participants were lost to follow-up, leaving 157 in the analytic sample (Figure 1). All participants identified as Black or African American, and 15 (9.6%) also identified as Hispanic or Latina. Mean age was 29.9 years (SD 4.0), and enrollment occurred early in pregnancy (mean 15.3 weeks, SD 2.0). Educational attainment was high (104 participants [66.2%] held a college degree or more), while insurance and income were more varied: 75 (47.8%) had Medicaid, 63 (40.1%) had employer-based private coverage, and 14 (8.9%) were uninsured. Just under half were nulliparous (47.8%), and none had a prior preterm birth. Mean pre-pregnancy body mass index was 28.9 kg/m2 (SD 9.8), with 48 participants (30.6%) at 30 kg/m2 or above. None of these characteristics differed significantly by HDP status (Table 1).

**Figure 1.**
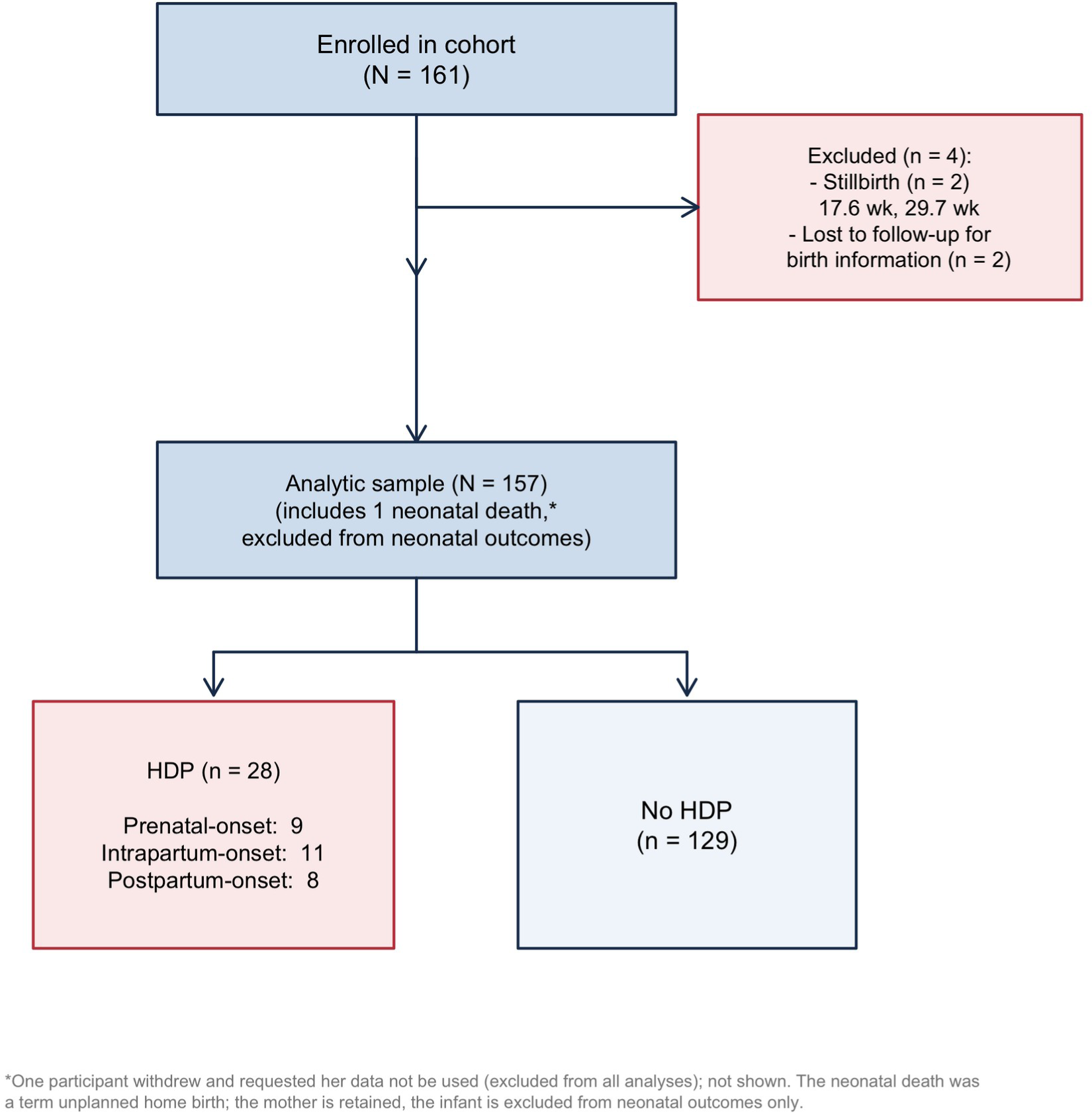
Participant flow. Of 161 participants enrolled in the cohort, 2 were excluded for stillbirth and 2 for loss to follow-up for birth information, leaving 157 in the analytic sample. One participant who withdrew and asked that her data not be used is not shown. The analytic sample includes one neonatal death, a term unplanned home birth, for whom maternal outcomes are retained and neonatal outcomes excluded. Among the 157 participants, 28 developed a hypertensive disorder of pregnancy (HDP), with onset classified as prenatal (n = 9), intrapartum (n = 11), or postpartum (n = 8).

**Table 1.** Participant characteristics by hypertensive disorders of pregnancy (HDP) status.

| **Characteristic** | **Overall (N=157)** | **HDP (n=28)** | **No HDP (n=129)** | **p-value** |
|---|---|---|---|---|
| Age, mean (SD), years | 29.9 (4.0) | 31.1 (4.4) | 29.6 (3.9) | 0.115 |
| Missing, n | 2 | 1 | 1 |  |
| GA at enrollment, mean (SD), weeks | 15.3 (2.0) | 15.0 (2.1) | 15.3 (1.9) | 0.491 |
| **Race (may select >1)** |  |  |  | **—** |
| Black / African American | 157 (100.0%) | 28 (100.0%) | 129 (100.0%) |  |
| White | 11 (7.0%) | 1 (3.6%) | 10 (7.8%) |  |
| American Indian / Alaska Native | 1 (0.6%) | 0 (0.0%) | 1 (0.8%) |  |
| Native Hawaiian / Pacific Islander | 1 (0.6%) | 0 (0.0%) | 1 (0.8%) |  |
| Asian | 1 (0.6%) | 0 (0.0%) | 1 (0.8%) |  |
| Other | 0 (0.0%) | 0 (0.0%) | 0 (0.0%) |  |
| **Ethnicity** |  |  |  | **1.000** |
| Not Hispanic or Latina | 141 (90.4%) | 26 (92.9%) | 115 (89.8%) |  |
| Hispanic or Latina | 15 (9.6%) | 2 (7.1%) | 13 (10.2%) |  |
| Missing, n | 1 | 0 | 1 |  |
| **Education** |  |  |  | **0.947** |
| 8th grade or less | 0 (0.0%) | 0 (0.0%) | 0 (0.0%) |  |
| Some high school | 2 (1.3%) | 0 (0.0%) | 2 (1.6%) |  |
| High school graduate/GED | 11 (7.0%) | 1 (3.6%) | 10 (7.8%) |  |
| Some college/technical school | 40 (25.5%) | 8 (28.6%) | 32 (24.8%) |  |
| College graduate | 71 (45.2%) | 13 (46.4%) | 58 (45.0%) |  |
| Some graduate work/degree | 33 (21.0%) | 6 (21.4%) | 27 (20.9%) |  |
| **Insurance** |  |  |  | **0.126** |
| Medicaid | 75 (47.8%) | 15 (53.6%) | 60 (46.5%) |  |
| Private (employer) | 63 (40.1%) | 7 (25.0%) | 56 (43.4%) |  |
| Private (marketplace) | 5 (3.2%) | 2 (7.1%) | 3 (2.3%) |  |
| Other | 0 (0.0%) | 0 (0.0%) | 0 (0.0%) |  |
| Uninsured | 14 (8.9%) | 4 (14.3%) | 10 (7.8%) |  |
| **Household income** |  |  |  | **0.745** |
| <\$25,000 | 25 (16.0%) | 4 (14.3%) | 21 (16.4%) |  |
| \$25,000–\$49,999 | 30 (19.2%) | 5 (17.9%) | 25 (19.5%) |  |
| \$50,000–\$74,999 | 28 (17.9%) | 7 (25.0%) | 21 (16.4%) |  |
| \$75,000–\$99,999 | 21 (13.5%) | 2 (7.1%) | 19 (14.8%) |  |
| ≥\$100,000 | 52 (33.3%) | 10 (35.7%) | 42 (32.8%) |  |
| Missing, n | 1 | 0 | 1 |  |
| **Difficulty affording basics (resource strain)** |  |  |  | **0.756** |
| Very hard | 6 (3.8%) | 0 (0.0%) | 6 (4.7%) |  |
| Hard | 10 (6.4%) | 1 (3.6%) | 9 (7.0%) |  |
| Somewhat hard | 43 (27.4%) | 7 (25.0%) | 36 (27.9%) |  |
| Not very hard | 98 (62.4%) | 20 (71.4%) | 78 (60.5%) |  |
| **Marital status** |  |  |  | **0.521** |
| Single | 75 (48.1%) | 15 (53.6%) | 60 (46.9%) |  |
| Married | 81 (51.9%) | 13 (46.4%) | 68 (53.1%) |  |
| Missing, n | 1 | 0 | 1 |  |
| **Employment** |  |  |  | **0.145** |
| Working now | 103 (65.6%) | 16 (57.1%) | 87 (67.4%) |  |
| Temporarily laid off / on leave | 7 (4.5%) | 1 (3.6%) | 6 (4.7%) |  |
| Unemployed | 7 (4.5%) | 3 (10.7%) | 4 (3.1%) |  |
| Retired | 0 (0.0%) | 0 (0.0%) | 0 (0.0%) |  |
| Disabled | 0 (0.0%) | 0 (0.0%) | 0 (0.0%) |  |
| Homemaker | 25 (15.9%) | 4 (14.3%) | 21 (16.3%) |  |
| Student | 9 (5.7%) | 1 (3.6%) | 8 (6.2%) |  |
| Other | 6 (3.8%) | 3 (10.7%) | 3 (2.3%) |  |
| Gravidity, mean (SD) | 2.5 (1.5) | 2.6 (1.8) | 2.5 (1.4) | 0.884 |
| **Nulliparous** |  |  |  | **0.273** |
| Yes | 75 (47.8%) | 16 (57.1%) | 59 (45.7%) |  |
| No | 82 (52.2%) | 12 (42.9%) | 70 (54.3%) |  |
| **Prior preterm birth** |  |  |  | **1.000** |
| Yes | 0 (0.0%) | 0 (0.0%) | 0 (0.0%) |  |
| No | 157 (100.0%) | 28 (100.0%) | 129 (100.0%) |  |
| Pre-pregnancy BMI, mean (SD) | 28.9 (9.8) | 30.6 (9.4) | 28.5 (9.9) | 0.281 |
| **Pre-pregnancy BMI ≥30** |  |  |  | **0.515** |
| Yes | 48 (30.6%) | 10 (35.7%) | 38 (29.5%) |  |
| No | 109 (69.4%) | 18 (64.3%) | 91 (70.5%) |  |
| **Tobacco use in pregnancy** |  |  |  | **0.330** |
| Yes | 2 (1.3%) | 1 (3.6%) | 1 (0.8%) |  |
| No | 153 (98.7%) | 27 (96.4%) | 126 (99.2%) |  |
| Missing, n | 2 | 0 | 2 |  |
| **Gestational diabetes** |  |  |  | **0.178** |
| Yes | 9 (5.8%) | 3 (11.5%) | 6 (4.7%) |  |
| No | 145 (94.2%) | 23 (88.5%) | 122 (95.3%) |  |
| Missing, n | 3 | 2 | 1 |  |
| **Anemia in pregnancy** |  |  |  | **0.681** |
| Yes | 50 (31.8%) | 8 (28.6%) | 42 (32.6%) |  |
| No | 107 (68.2%) | 20 (71.4%) | 87 (67.4%) |  |

*Values are mean (SD) or n (%). Denominators reflect non-missing observations; missing counts are shown where present. P-values from Welch's t-test (continuous) or the chi-square test, with Fisher's exact test when any expected cell count was <5 (categorical). Analytic N = 157.*

### Hypertensive disorder development and timing

Twenty-eight participants (17.8%) developed a hypertensive disorder of pregnancy (Table 2). Onset was prenatal in 9 (5.7%), intrapartum in 11 (7.0%), and postpartum in 8 (5.1%) (Figure 2); two-thirds of all cases (19 of 28) first appeared at or after the onset of labor rather than during prenatal care. Across the 28 cases, 23 (14.6%) were preeclampsia (16 with severe features, 7 mild) and 5 (3.2%) were gestational hypertension, classified by the most severe diagnosis through 6 weeks postpartum; no eclampsia or HELLP syndrome occurred. Among the 13 preeclampsia cases diagnosed antenatally, mean gestational age at diagnosis was 38.4 weeks (SD 2.5), and only 2 were early-onset before 34 weeks (Supplemental Table S1).

**Figure 2.**
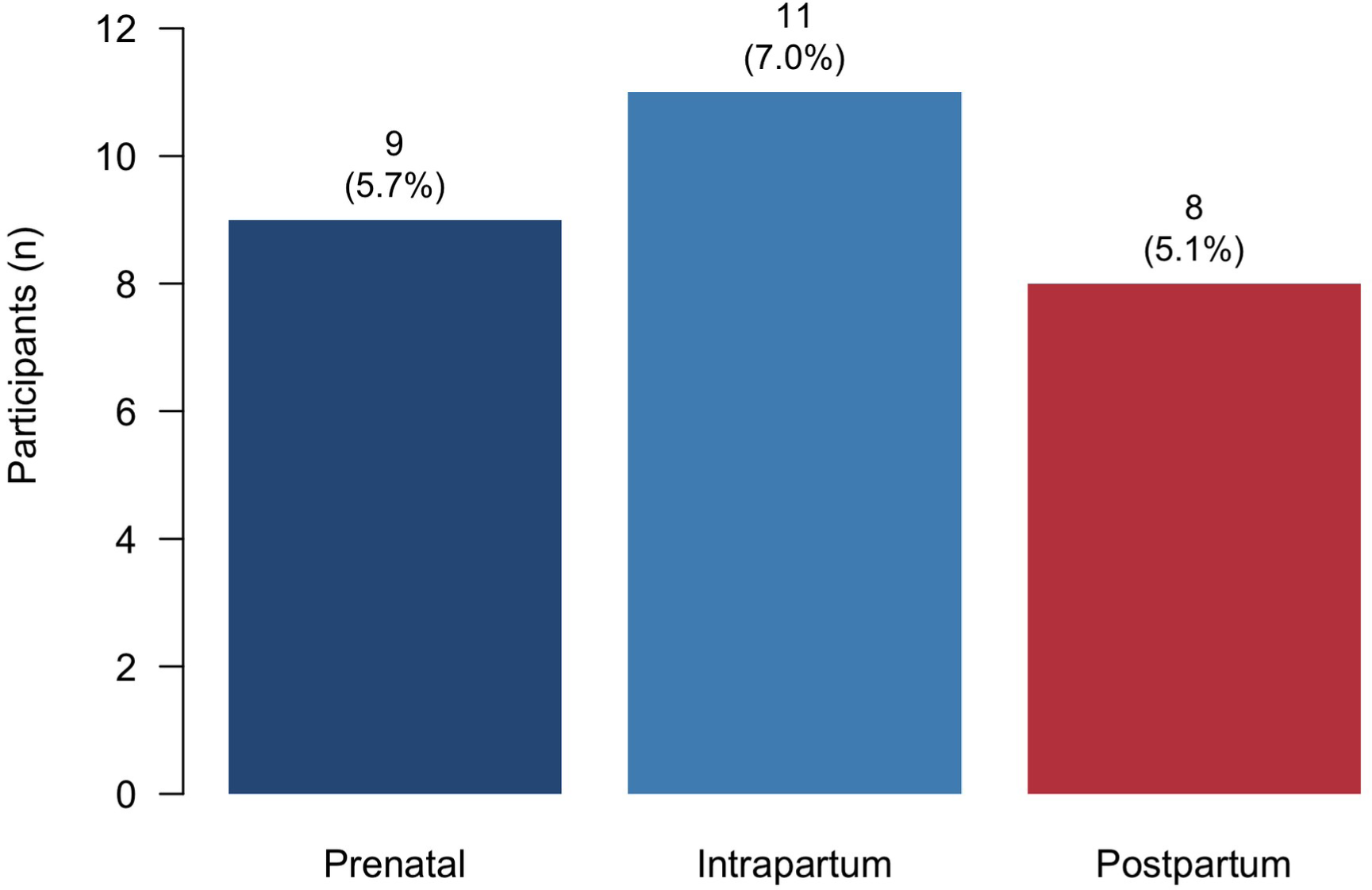
Hypertensive disorders of pregnancy by onset timing. Among 157 Black mothers, 28 (17.8%) developed a hypertensive disorder of pregnancy: 9 (5.7%) with prenatal onset, 11 (7.0%) with intrapartum onset, and 8 (5.1%) with postpartum onset. Bars show the number of participants in each onset category, with percentages of the full cohort shown above each bar. Onset was determined by medical-record review, and each participant was assigned a single onset category.

**Table 2.** Prevalence, onset timing, and type of hypertensive disorders of pregnancy.

| **Outcome** | **n** | **% (of cohort)** |
|---|---|---|
| **Any HDP (any onset)** | **28** | **17.8%** |
| Prenatal-onset | 9 | 5.7% |
| Intrapartum-onset | 11 | 7.0% |
| Postpartum-onset | 8 | 5.1% |
| **HDP type (most severe diagnosis through 6 wk pp)** |  |  |
| Preeclampsia | 23 | 14.6% |
| — with severe features | 16 |  |
| — mild (without severe features) | 7 |  |
| Gestational hypertension | 5 | 3.2% |
| HELLP syndrome (coded diagnosis) | 0 | 0.0% |
| Eclampsia (coded diagnosis) | 0 | 0.0% |
| **Type by onset timing** |  |  |
| Prenatal — preeclampsia, severe | 5 |  |
| Prenatal — preeclampsia, mild | 2 |  |
| Prenatal — gestational hypertension | 2 |  |
| Intrapartum — preeclampsia, severe | 8 |  |
| Intrapartum — preeclampsia, mild | 2 |  |
| Intrapartum — gestational hypertension | 1 |  |
| Postpartum — preeclampsia, severe | 3 |  |
| Postpartum — preeclampsia, mild | 3 |  |
| Postpartum — gestational hypertension | 2 |  |
| **Severe-range BP, any timepoint** | **6** | **3.8%** |

*Onset (prenatal, intrapartum, or postpartum) was determined by medical-record review under ACOG criteria; each participant is assigned a single onset category. HDP type reflects the most severe diagnosis through 6 weeks postpartum (chart review); HELLP and eclampsia rows are from coded fields. Onset and type are two cross-classifications of the same 28 cases and should not be summed.*

The care pathway, from birth center admission through transfer, independently tracked onset timing (Supplemental Figure S1). Nearly all participants with prenatal-onset HDP were never admitted to the birth center in labor, consistent with antenatal identification and referral, whereas most intrapartum-onset cases were admitted in labor and subsequently transferred. Because care pathway was recorded separately from the record review used to determine onset, this concordance provides convergent support for the onset classification.

Blood pressure differed modestly between groups during pregnancy and diverged sharply after birth (Figure 3, Supplemental Table S2). Among participants who developed HDP, mean systolic pressure was 114.1 mmHg (SD 10.7) at the early prenatal visit and 114.4 (SD 10.7) at the late visit, compared with 107.9 (SD 8.9) and 108.5 (SD 9.8) among those who did not. The widest separation appeared at 1 to 2 weeks postpartum, when mean systolic pressure among participants with HDP reached 127.2 mmHg (SD 15.4) versus 116.3 (SD 10.7), and mean diastolic reached 86.6 (SD 9.9) versus 75.8 (SD 8.4); values declined by four to six weeks in both groups. Blood pressure was recorded for most participants at the prenatal visits (156 of 157 [99%] early, 149 [95%] late) but fewer at the postpartum visits (60 [38%] at 1–2 weeks, 125 [80%] at 4–6 weeks). The incidence of subsequent HDP was substantially higher among participants with prenatal blood pressure in the stage 1 hypertension range (130–139 mmHg systolic or 80–89 mmHg diastolic) than among normotensive participants (<130/80 mmHg): 47.4% (9/19) versus 13.9% (19/137) (Supplemental Table S4).

**Figure 3.**
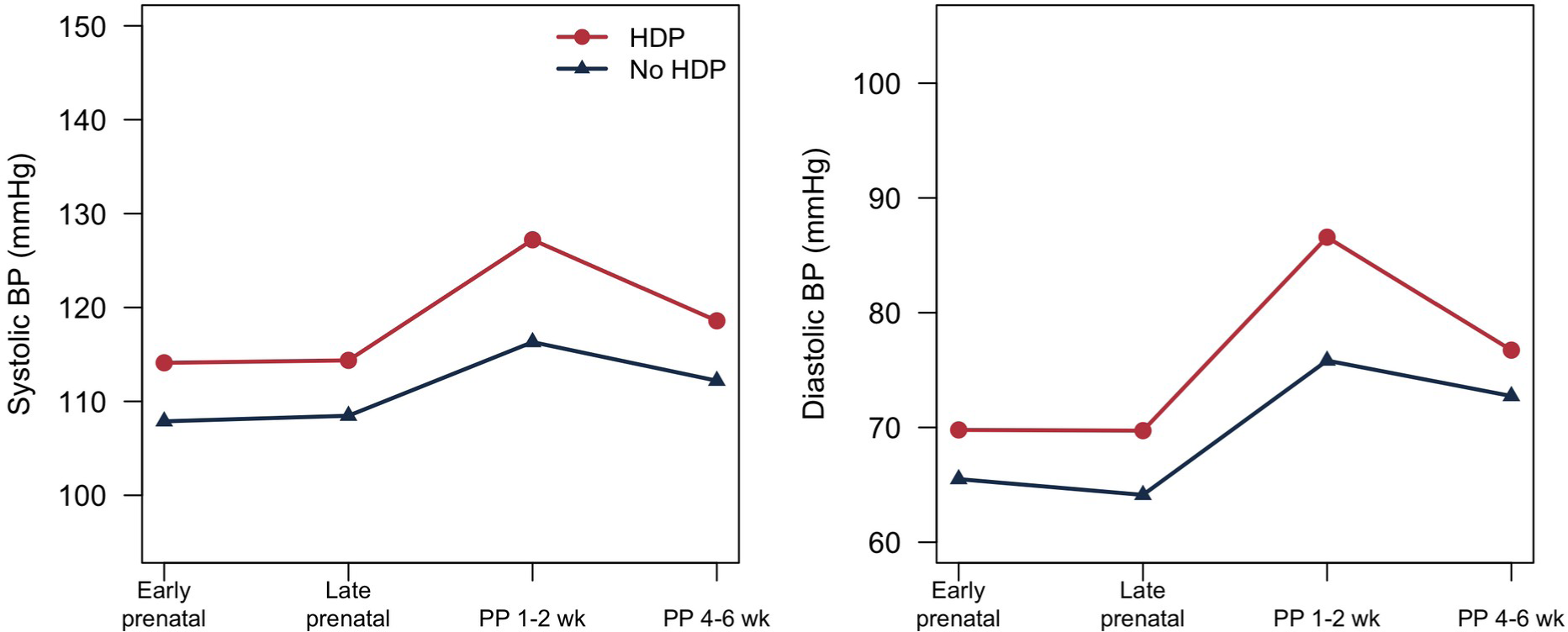
Blood pressure trajectory by HDP status. Mean systolic (left panel) and diastolic (right panel) blood pressure across two prenatal study visits (early, 10 to 17 weeks; late, 26 to 32 weeks) and two postpartum time points (1 to 2 and 4 to 6 weeks), among participants with HDP (coral circles) and without HDP (navy triangles). The groups separated most at 1 to 2 weeks postpartum. Postpartum values were available for a subset of participants; see Supplemental Table S2 for the numbers of participants contributing at each time point.

### Pregnancy outcomes by HDP status

Mean gestational age at birth was 39.4 weeks (SD 1.8) and did not differ by HDP status; 12 participants (7.6%) gave birth before 37 weeks. Overall, 133 participants (84.7%) had a vaginal birth and 24 (15.3%) a cesarean. Differences by HDP status were pronounced across measures of intervention and escalation (Table 3). Participants with HDP were more likely to have a cesarean birth (39.3% vs 10.1%, p<0.001), to be transferred to a hospital (55.0% vs 18.0%, p<0.001), and to give birth at an outside hospital (78.6% vs 32.8%, p<0.001). All 5 maternal readmissions within 2 weeks occurred among participants with HDP (18.5% vs 0%, p<0.001). Other severe maternal morbidity was uncommon, and there were no maternal deaths.

**Table 3.** Delivery and neonatal outcomes by HDP status.

| **Characteristic** | **Overall (N=157)** | **HDP (n=28)** | **No HDP (n=129)** | **p-value** |
|---|---|---|---|---|
| GA at delivery, mean (SD), weeks | 39.4 (1.8) | 39.2 (2.1) | 39.4 (1.8) | 0.594 |
| Preterm birth <37 wk, n (%) | 12 (7.6%) | 3 (10.7%) | 9 (7.0%) | 0.450 |
| Vaginal birth, n (%) | 133 (84.7%) | 17 (60.7%) | 116 (89.9%) | <0.001 |
| Cesarean delivery, n (%) | 24 (15.3%) | 11 (39.3%) | 13 (10.1%) | <0.001 |
| Delivered at outside hospital, n (%) | 64 (41.0%) | 22 (78.6%) | 42 (32.8%) | <0.001 |
| Transfer ABC→hospital, n (%) | 31 (23.7%) | 11 (55.0%) | 20 (18.0%) | <0.001 |
| Maternal ICU admission, n (%) | 1 (0.6%) | 1 (3.6%) | 0 (0.0%) | 0.179 |
| Blood transfusion, n (%) | 2 (1.3%) | 0 (0.0%) | 2 (1.6%) | 1.000 |
| Unplanned surgery, n (%) | 4 (2.6%) | 2 (7.1%) | 2 (1.6%) | 0.148 |
| D&C in first week pp, n (%) | 2 (1.3%) | 1 (3.7%) | 1 (0.8%) | 0.331 |
| Maternal readmission ≤2 wk, n (%) | 5 (3.3%) | 5 (18.5%) | 0 (0.0%) | <0.001 |
| Maternal death, n (%) | 0 (0.0%) | 0 (0.0%) | 0 (0.0%) | — |
| Birth weight, mean (SD), g | 3236 (540) | 3081 (635) | 3269 (515) | 0.158 |
| Missing, n | 1 | 1 | 0 |  |
| SGA/IUGR, n (%) | 13 (8.5%) | 4 (14.3%) | 9 (7.2%) | 0.258 |
| 5-min Apgar <7, n (%) | 3 (2.0%) | 0 (0.0%) | 3 (2.4%) | 1.000 |
| Neonatal anomalies, n (%) | 7 (4.6%) | 1 (3.7%) | 6 (4.8%) | 1.000 |

*Values are mean (SD) or n (%). Stillbirths are excluded from the analytic sample; the one neonatal death (unplanned home birth) is excluded from neonatal outcomes but retained for maternal outcomes. P-values as in Table 1.*

Neonatal outcomes were similar between groups. Mean birth weight was 3236 g (SD 540) and did not differ significantly by HDP status (3081 g vs 3269 g, p=0.16). Thirteen infants (8.5%) were small for gestational age, 3 (2.0%) had a 5-minute Apgar below 7, and 7 (4.6%) had congenital anomalies, none differing by maternal HDP status. One neonatal death occurred at term following a precipitous unplanned home birth complicated by shoulder dystocia, in a participant without HDP.

## Discussion

In this cohort of 157 Black mothers initiating care at a community birth center, 17.8% developed a hypertensive disorder of pregnancy. In fewer than one-third of cases, hypertensive disease presented during prenatal care; in the remaining two-thirds, it first developed during labor or after birth in people whose pregnancies had appeared low-risk throughout the antenatal period. Those who developed hypertensive disease were substantially more likely to be transferred to a hospital, to give birth by cesarean, and to be admitted to a hospital in the first 2 weeks postpartum. Blood pressures peaked at 1 to 2 weeks postpartum in all participants; in the HDP group, the degree of change from prenatal to postpartum was greater than in the non-HDP group. Together these findings indicate that in a population selected as low-risk during pregnancy, hypertensive disease most often manifested at or after the onset of labor, then became most acute in the first two weeks postpartum.

At this birth center, a continuous, stratified risk-assessment system is used, and established maternal and pregnancy risk factors for HDP would score as moderate or highest risk and are largely incompatible with a plan for birth in a freestanding birth center.[28] Thus, these Black mothers were a truly low-risk population for HDP, in both medical and pregnancy history. Few studies detail the trajectories of such low-risk mothers.

Despite their low-risk status, nearly 20% of this group of Black mothers developed a HDP. In large observational studies of U.S. populations, up to 8% of pregnancies involve HDP, a rate that has risen from 2.79% in 1989 to 8.22% in 2020; our observed rate was over twice this national rate (Supplemental Table S3).[29] Nulliparous people have a known increased risk of HDP, and nearly half (47.8%) of our sample was nulliparous, which could help explain the high observed rate.

Black people also develop HDP at increased rates compared to mothers of other race and ethnicities. In our low-risk cohort, social and genetic contributors could operate even without traditional comorbidities.[30] In particular, chronic stress from racism and discrimination is correlated with preeclampsia risk even among Black people with higher social circumstances and educational attainment, as in many of the people in this study.

Although participants received midwife-led care with enhanced psychosocial support from providers who were majority Black, HDP rates were similar to national estimates for Black mothers. The observational design cannot establish any protective influence of this care.

Our finding that most participants were diagnosed late in pregnancy is consistent with other studies of low-risk mothers.[27,31] In keeping with national guidelines, the freestanding birth center accelerates prenatal visit frequency to every 2 weeks after 28 weeks and at least weekly after 36 weeks, and blood pressures are collected at least every 4 hours during labor to catch HDP development.

Participants whose prenatal blood pressures reached the range of stage 1 hypertension (130s systolic or 80s diastolic) at any point in pregnancy were more likely to develop HDP than those with lower measurements. In a recent analysis of prospectively recruited nulliparous mothers, participants with stage 1 hypertension blood pressures in early pregnancy developed HDP 37.8% of the time; similarly, 47.4% of participants with a prenatal stage 1 hypertension blood pressure in our cohort went on to develop HDP (Supplemental Table S4).[32] These results point to the importance of increased HDP surveillance for otherwise low-risk clients with any elevated antenatal blood pressures.

### Implications for community birth center practice

The most pronounced increase in blood pressures occurred during the first 1 to 2 weeks postpartum, highlighting this period as an important window for hypertension surveillance. The higher pressures we captured at 1 to 2 weeks may reflect ongoing postpartum change rather than the exact physiologic peak, which typically occurs between 3 and 7 days postpartum.[4] Postpartum hypertension may persist or worsen following a hypertensive pregnancy, or develop for the first time after a normotensive one.[1] Our findings suggest limitations in antenatal risk stratification, and that current birth center screening protocols may not accurately identify those at greatest risk for HDP during the intrapartum and postpartum periods.

ACOG recommends postpartum care as an ongoing process, with contact within the first 3 weeks after birth, and for patients with HDP a blood pressure evaluation no later than 7 to 10 days postpartum, or within 72 hours for severe hypertension.[33] Despite these recommendations, early postpartum follow-up is often incomplete; in one national analysis, only 13.7% of individuals with HDP received recommended blood pressure screening within 10 days of birth.[34]

At the birth center where most participants received care, postpartum care included a home visit approximately 1 to 2 days after birth, an early postpartum encounter at 1 to 2 weeks, and a comprehensive visit at approximately 6 weeks. Following vaginal birth, however, the 1 to 2 week encounter was frequently conducted through telehealth and did not routinely include objective blood pressure measurement. This telehealth visit promotes comfort and convenience, but a surveillance gap remained during the early postpartum period, when this cohort showed its greatest increase in blood pressure. Given that two-thirds of HDP in this sample was identified during the intrapartum or early postpartum period, timely and well-defined transfer and escalation protocols may be needed to help providers identify presentations outside the antepartum screening window.

Clinicians should prioritize reliable blood pressure assessment during the first 2 weeks postpartum using home or in-person visits with validated cuffs and remote monitoring. Structured remote monitoring programs can improve early postpartum BP ascertainment and may reduce racial disparities in surveillance.[35,36,37,38] Telehealth can remain part of this model when paired with objective home BP measurement and clear referral pathways.

This study has several strengths. It draws on a well-characterized, prospectively enrolled cohort of Black mothers in midwife-led care, underrepresented in the hypertensive-disorders literature, and examined onset timing across the prenatal, intrapartum, and postpartum windows rather than as a single prenatal event. The independent correspondence between onset timing and the documented care pathway lends internal support to the onset classification. Several limitations should also be considered. This was a descriptive analysis of a single birth center cohort, and the 28 hypertensive cases provided limited power for between-group comparisons; the associations reported are unadjusted and should not be interpreted as causal. Onset timing was determined through retrospective health-record review by a single clinician reviewer, so reliability could not be quantified. Postpartum blood pressure was available for a minority of participants, particularly at 1 to 2 weeks, so those findings should be interpreted with caution. Because participants frequently received postpartum care across multiple settings whose records were not fully available, we could not determine whether individual participants received guideline-concordant follow-up. The higher HDP rate among participants with stage 1-range readings was based on a small subgroup and should be regarded as exploratory. As an analysis of a single, all-Black birth center cohort, the findings may not generalize to birth centers serving other populations or operating under different transfer and risk-selection protocols.

Future research should examine HDP across more racially and ethnically diverse birth-center populations, as aggregation of groups may obscure meaningful differences in risk.[3] Prospective studies are needed to determine whether specific features of birth center care, including continuity with midwives and education related to nutrition, physical activity, and stress, reduce the risk, severity, or timing of HDP. Additional work should evaluate whether early physiologic changes detectable through wearable technologies can improve prediction of HDP. Finally, given known associations between HDP and long-term cardiovascular sequelae, studies are needed to understand how the timing and severity of HDP affect cardiovascular outcomes, particularly among otherwise low-risk Black mothers in community-based, midwifery-led care.[1,4,27]

## CRediT authorship contribution statement

Curisa M. Tucker: Conceptualization, Methodology, Formal analysis, Visualization, Writing – original draft, Writing – review & editing. Abby J. Britt: Writing – original draft, Writing – review & editing. Renee Byfield: Writing – original draft, Writing – review & editing. Molly Szczech: Writing – original draft, Writing – review & editing. Erica N. Davis: Writing – original draft, Writing – review & editing. Alexis D. Amore: Writing – original draft, Writing – review & editing. Nicole S. Carlson: Conceptualization, Data curation, Supervision, Writing – review & editing.

## Ethics approval

The parent cohort study was approved by the Emory University Institutional Review Board (approval #00002852, approved 9 August 2021). All participants provided written informed e-consent. The University of South Carolina Institutional Review Board determined this secondary analysis of existing cohort data to be exempt from review (5 December 2025); the analysis used coded data under a data use agreement, posed minimal risk, and maintained the appropriate protocols for protecting participant rights and privacy.

## Data availability

The individual-level data underlying this study are not publicly available. Under the study’s data management and sharing plan, the clinical database is maintained on a secured, access-controlled network drive at Emory University and participant study records are housed at the Emory University School of Nursing. Consistent with the HIPAA Standards for Privacy of Individually Identifiable Health Information, individual patient records and identifiers are not shared outside the investigative team, and data are shared externally only in aggregate. The aggregate data supporting the findings are reported within the article and its supplementary materials. Further inquiries may be directed to the senior author, subject to institutional approvals and the applicable privacy protections.

## Declaration of generative AI and AI-assisted technologies in the manuscript preparation process

During the preparation of this work the authors used Claude (Anthropic) in order to assist with statistical code review and figure preparation. After using this tool, the authors reviewed and edited the content as needed and take full responsibility for the content of the published article.

## Acknowledgements

The authors thank the members of the Community Accountability Partners advisory board and the mothers who participated in the WOIA study.

