## Supplementary Materials for "Hypertensive Disorders of Pregnancy in a Community-Based Cohort of Black Mothers: Incidence, Onset Timing, and Blood Pressure Trajectories"

### Supplementary Material

#### Supplemental Figure S1

**Supplemental Figure S1.** Care pathway by HDP onset timing. Distribution of birth-center care pathway within each onset group (prenatal, intrapartum, postpartum) and among participants without HDP. Care pathways, recorded independently of the onset chart review, range from never admitted to the birth center in labor, to admitted and then transferred, to birthed at the center with postpartum transfer, to birthed at the center with no transfer. Bars show the percentage within each onset group, and group sizes (n) appear on the horizontal axis. The correspondence between onset timing and care pathway provides convergent support for the onset classification.

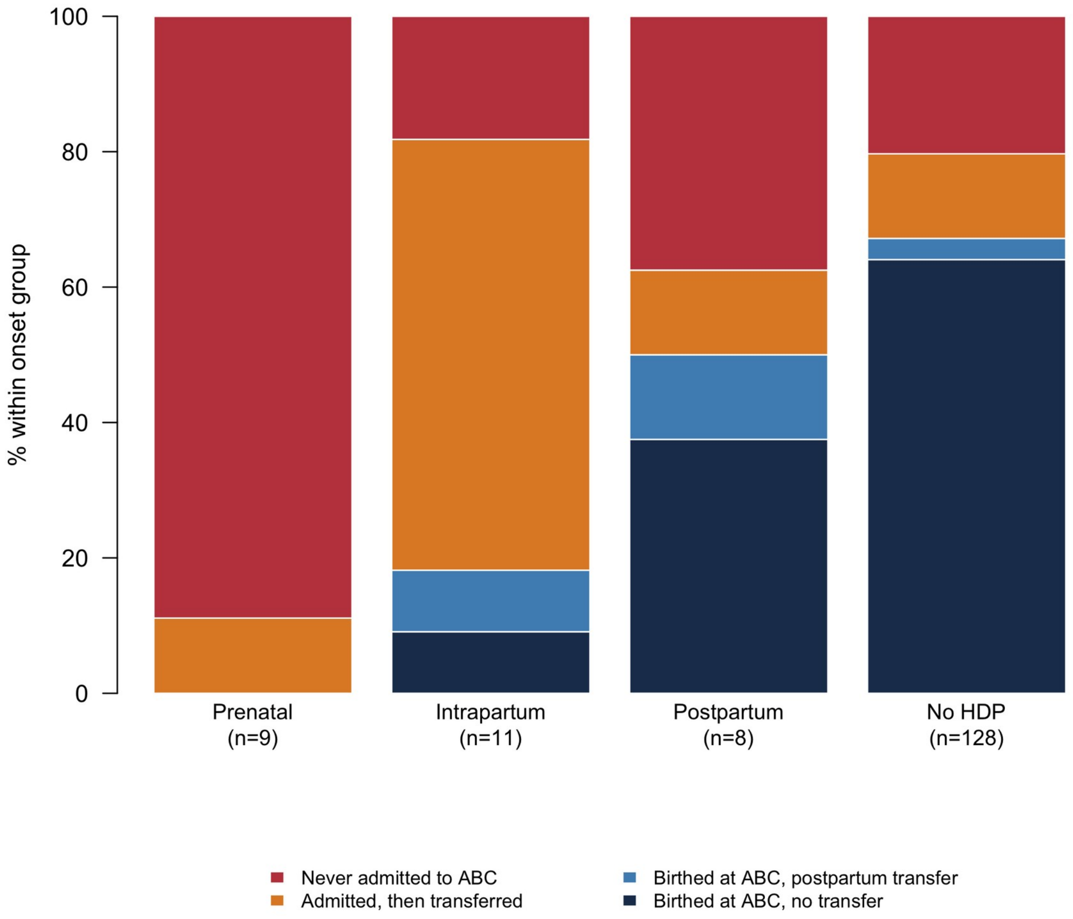


#### Supplemental Table S1

**Supplemental Table S1.** Gestational age at diagnosis and timing of preeclampsia.

| Measure | n | Mean (SD), wk | Median (IQR), wk |
| --- | --- | --- | --- |
| GA at preeclampsia diagnosis | 13 | 38.4 (2.5) | 39.0 (38.1–40.1) |
| GA at gestational hypertension diagnosis | 6 | 36.4 (4.1) | 37.1 (32.9–39.6) |
| Early-onset PE (<34 wk), n (%) of PE | 13 | 2 (15.4%) | |
| Late-onset PE (≥34 wk), n (%) of PE | 13 | 11 (84.6%) | |

*Summaries are limited to participants with a recorded antenatal diagnosis gestational age (GA). Early- vs late-onset preeclampsia defined at 34 weeks. Intrapartum- and postpartum-onset cases have no antenatal diagnosis GA and are not represented here.*

#### Supplemental Table S2

**Supplemental Table S2.** Blood pressure across pregnancy and the postpartum period, by HDP status.

| BP measure | Early prenatal (10–17 wk) | Late prenatal (26–32 wk) | PP 1–2 wk | PP 4–6 wk |
| --- | --- | --- | --- | --- |
| N with measure | 156 | 149 | 60 | 125 |
| Systolic, overall | 109.0 (9.5) | 109.5 (10.2) | 119.8 (13.2) | 113.2 (10.2) |
| Systolic, HDP | 114.1 (10.7) | 114.4 (10.7) | 127.2 (15.4) | 118.6 (11.0) |
| Systolic, No HDP | 107.9 (8.9) | 108.5 (9.8) | 116.3 (10.7) | 112.2 (9.8) |
| Diastolic, overall | 66.3 (7.9) | 65.1 (7.6) | 79.2 (10.1) | 73.3 (8.5) |
| Diastolic, HDP | 69.8 (8.2) | 69.7 (8.6) | 86.6 (9.9) | 76.7 (10.0) |
| Diastolic, No HDP | 65.5 (7.6) | 64.1 (6.9) | 75.8 (8.4) | 72.7 (8.0) |

*Values are mean (SD), mmHg. Physiologically implausible readings were set to missing. Postpartum values were recorded at scheduled 1–2 and 4–6 week visits.*

#### Supplemental Table S3

**Supplemental Table S3.** Cohort rates in the context of published benchmarks.

| Outcome | Cohort n | Cohort % | General / Black-women benchmark | Birth-center benchmark | Source |
| --- | --- | --- | --- | --- | --- |
| Any HDP (any onset) | 28 | 17.8% | ~8% of US pregnancies (2.79% in 1989 to 8.22% in 2020); cohort over twice the national rate | Risk-selected out | [1] |
| Gestational hypertension | 6 | 3.8% | 5.4% US | — | [2] |

| | | | | | |
|---|---|---|---|---|---|
| Preeclampsia (coded antenatally) | 13 | 8.3% | 5.2% US; higher among Black women | — | [2] |
| Preeclampsia with severe features | 9 | 69.2% of PE | No single accepted rate (subset of PE) | — | — |
| Eclampsia | 0 | 0.0% | <0.3% US, declining over time | Usually transferred | [1][3] |
| HELLP syndrome | 0 | 0.0% | <1% | — | — |
| Cesarean delivery | 24 | 15.3% | ~32% all US; ~26.5% low-risk US | 4.4% (NBCS); 6.1% (NBCS II) | [4][5][6][7] |
| Transfer to hospital | 31 | 23.7% | — | 15.8% (NBCS); ~16% (NBCS II) | [6][7] |

*Type counts (gestational hypertension, preeclampsia, severe features) reflect diagnoses coded antenatally, to align with how the published benchmarks are defined; the composite HDP type classification in Table 2, which assigns every case, including intrapartum- and postpartum-onset cases, its most severe diagnosis through 6 weeks postpartum, therefore reports larger type counts. Cohort rates are shown against general and race-specific US referents and freestanding birth-center referents; the cohort is predominantly risk-selected and all Black. No single accepted population rate exists for preeclampsia with severe features or for HELLP as shown.*


[1] Bruno AM, Allshouse AA, Metz TD, Theilen LH. Trends in hypertensive disorders of pregnancy in the United States from 1989 to 2020. Obstet Gynecol. 2022;140(1):83–86.

[2] Minhas AS, Ogunwole SM, Vaught AJ, et al. Racial disparities in cardiovascular complications with pregnancy-induced hypertension in the United States. Hypertension. 2021;78(2):480–488.

[3] Singh GK, Siahpush M, Liu L, Allender M. Racial/ethnic, nativity, and sociodemographic disparities in maternal hypertension in the United States, 2014–2015. Int J Hypertens. 2018;2018:7897189.

[4] Osterman MJK, Hamilton BE, Martin JA, Driscoll AK, Valenzuela CP. Births: final data for 2024. Natl Vital Stat Rep. 2026;75.

[5] Beer RJ, Osterman MJK, Rossen LM. Low-risk cesarean delivery rates by county of birth in the United States. Obstet Gynecol. 2025;146(6):877–880.

[6] Rooks JP, Weatherby NL, Ernst EK, Stapleton S, Rosen D, Rosenfield A. Outcomes of care in birth centers. The National Birth Center Study. N Engl J Med. 1989;321(26):1804–1811.

[7] Stapleton SR, Osborne C, Illuzzi J. Outcomes of care in birth centers: demonstration of a durable model. J Midwifery Womens Health. 2013;58(1):3–14.


#### Supplemental Table S4

**Supplemental Table S4.** Participants with elevated but below-diagnostic prenatal blood pressure (highest prenatal reading in the 130s systolic or 80s diastolic, without ever reaching 140/90 during pregnancy; n = 19).

| Subject ID | SBP early | SBP late | DBP early | DBP late | HDP onset | Developed HDP | Preeclampsia | Gestational HTN |
|---|---|---|---|---|---|---|---|---|
| 1 | 118 | 98 | 80 | 62 | | No | | |

| | | | | | | | | |
|---|---|---|---|---|---|---|---|---|
| 2 | 124 | 114 | 82 | 62 | Postpartum | Yes | Yes | |
| 13 | 110 | 132 | 78 | 80 | Intrapartum | Yes | Yes | |
| 15 | 122 | 120 | 80 | 68 | Prenatal | Yes | Yes | |
| 16 | 106 | 130 | 60 | 70 | | No | | |
| 20 | 130 | 110 | 80 | 68 | | No | | |
| 24 | 139 | 134 | 80 | 89.5 | Prenatal | Yes | | Yes |
| 33 | 130 | 112 | 70 | 70 | | No | | |
| 75 | 122 | 122 | 70 | 80 | | No | | |
| 84 | 110 | 128 | 60 | 80 | | No | | |
| 93 | 136 | 110 | 80 | 78 | Intrapartum | Yes | Yes | |
| 94 | 128 | 128 | 80 | 74 | | No | | |
| 125 | 120 | 110 | 70 | 80 | | No | | |
| 127 | 123 | 132 | 68 | 70 | Prenatal | Yes | | Yes |
| 128 | 120 | 110 | 84 | 72 | Intrapartum | Yes | Yes | |
| 140 | 110 | 128 | 70 | 80 | Prenatal | Yes | Yes | |
| 147 | 104 | 104 | 60 | 80 | | No | | |
| 150 | 118 | 124 | 86 | 70 | | No | | |
| 155 | 118 | 132 | 78 | 80 | Intrapartum | Yes | Yes | |
| Total | | | | | Pre 4 / IP 4 / PP 1 | 9 | 7 | 2 |

*Of 137 participants who remained below 130/80 prenatally, 19 (13.9%) developed HDP, versus 9 of 19 (47.4%) here. Preeclampsia/gestational hypertension reflect the most severe diagnosis through 6 weeks postpartum. Blank onset = did not develop HDP.*
